# Sensitivity of landmark treatment comparisons to uncertain dates under refitted overlap weights

**DOI:** 10.64898/2026.12.22.26371082

**Authors:** Elena Krikun, Abedalrhman Alkhateeb

## Abstract

At a fixed time after diagnosis, patients who have not started endocrine therapy may still be receiving chemotherapy. We asked how sensitive the difference in chemotherapy prevalence between endocrine therapy initiators and non-initiators is to errors in treatment dates. We derived a method to determine whether the difference can reach a specified threshold when treatment groups change, logistic propensity scores are refitted and uncertain chemotherapy histories are allowed to vary. In 100 simulated cohorts, the method resolved 395 of 400 comparisons without exhaustive enumeration. All 395 results agreed with enumeration. In a separate survival simulation with 559 patients and no treatment effect, adjustment for chemotherapy reduced the mean estimated difference in 730-day restricted mean survival from 10.95 to 0.62 days. Among 559 patients with breast cancer, reclassifying 52 endocrine therapy starts within 30 days of the day-180 landmark could eliminate the weighted difference in chemotherapy prevalence when propensity scores were held fixed. After refitting, the difference remained at least 3.21 percentage points in magnitude when only 16 histories were uncertain. Allowing all absent chemotherapy records to be uncertain permitted either direction. Among 271 patients without a documented early chemotherapy start and with ascertainable timing, the adjusted survival difference was 39.8 days (95% bootstrap interval, **−14.1** to **95.1**). Interpretation depends on both treatment order and the completeness of treatment records.

## 1 Introduction

Consider two patients who have not begun endocrine therapy 180 days after a breast cancer diagnosis. One is completing chemotherapy. The other has no recorded chemotherapy and may have been able to start endocrine therapy much earlier. A landmark comparison places both in the same group. What does a survival difference between that group and patients who have already started endocrine therapy mean?

Landmark analysis begins follow-up at a specified date among patients who survive to that date (Anderson et al. 1983). Patients classified by a treatment received during follow-up must have survived long enough to receive it. Starting the comparison at a common landmark avoids attributing that guaranteed time to the treated group (Giobbie-Hurder et al. 2013; Agarwal et al. 2018). The timing of eligibility, classification and follow-up also determines which comparison the analysis can support (Hernán et al. 2016). Even with a common time origin, patients may have had different opportunities to initiate treatment. For example, a randomized trial in postmenopausal patients with node-positive disease compared starting tamoxifen during chemotherapy with starting it after chemotherapy (Albain et al. 2009). Under the sequential regimen, a patient still receiving chemotherapy may be following the planned schedule at the landmark. Tumor characteristics can inform decisions about both treatments (André et al. 2022). A history of chemotherapy may therefore carry information about prognosis, even if age and calendar year are balanced.

Overlap weighting emphasizes patients whose measured characteristics are compatible with either treatment group (Li et al. 2019). Overlap weights from logistic regression balance the means of included terms when a finite unpenalized fit exists (Li et al. 2018). That identity says little about a treatment history omitted from the model. Moreover, moving a recorded start across the landmark changes the group label used to estimate the weights. A single change can alter the contribution of every patient.

Several approaches address related forms of uncertainty. When treatment is misclassified, analysts can specify a model for recording errors or use validation data to estimate the relationship between recorded and actual treatment (Jonsson Funk and Landi 2014; Braun et al. 2017). Partial identification instead asks which distributions remain compatible with restrictions on misclassification (Molinari 2008). In sensitivity analyses for unmeasured confounding, one can vary inverse probability weights within a model for departures from the observed assignment mechanism (Zhao et al. 2019; Dorn and Guo 2023). In our application a chart review could change the assignment itself. The revised treatment labels determine which weights are possible through the fitted propensity model.

A different starting point is to count how many errors could change a conclusion. Heng and Shaw (2025) study changes to binary outcomes that alter a randomization test. In classification, Rosenfeld et al. (2020) bound the number of training labels that can change while preserving a prediction under randomized smoothing. Here the quantity to protect is a weighted difference in the prevalence of a second treatment. An error in an endocrine therapy date changes group membership, whereas an unresolved chemotherapy date changes the history being compared. These two errors play different roles even when they occur in the same record.

We ask how few endocrine therapy starts would have to cross the landmark for the weighted chemotherapy difference to reach a specified threshold, allowing unresolved chemotherapy histories to take any compatible value. We derive a sufficient condition that rules out a threshold for many possible reclassifications at once by using the logistic score equations. We compare the resulting minimum counts with exhaustive enumeration, examine the survival consequences of omitting chemotherapy in simulations and apply the method to breast cancer records. The threshold calculation itself uses no survival outcomes.

## 2 Treatment histories at the landmark

### 2.1 Populations and survival contrasts

Let *A* indicate recorded initiation of the index treatment by a landmark *L*. Let *C* indicate initiation of the second treatment by the same date. Both can equal one. Table 1 defines the comparisons. For survival time *T* measured from *L*, the restricted mean survival time (RMST) through *τ* is *E*{min(*T, τ*)} (Uno et al. 2014). Differences throughout are initiators minus non-initiators.

**Table 1.** Time and population definitions for the breast cancer comparison.

| Component | Definition |
|---|---|
| Time origin | Diagnosis. Baseline characteristics *X* should precede treatment deci-sions. |
| Landmark | Day 180. Include patients alive and under observation with follow-up beyond the landmark. |
| Group | Endocrine therapy started by day 180 versus no recorded start by then. Later starts do not change group. |
| Second treatment | Chemotherapy started by day 180, with uncertain histories recorded separately. |
| Survival horizon | The next 730 days, with earlier loss to follow-up treated as censoring. |
| Restriction | No documented chemotherapy start by day 180 and timing classified as ascertainable under the registry rule. |

We distinguish three analyses in the same order throughout. Omission uses *X* alone in the full cohort. Adjustment adds *C* in the full cohort. Restriction retains patients with ascertainable histories and *C* = 0, then uses *X*. For covariates *W*, let *e*(*W*) = *P* (*A* = 1 | *W*), *h* = *e*(1 − *e*) and let *m*_*a*_(*W*) denote the conditional restricted mean in group *a*. The overlap contrast within a specified cohort is

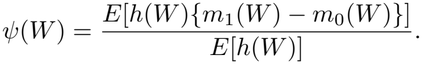

Changing *W* can change both the conditional means and the population receiving greatest weight. In simulations we deliberately evaluate omission against the full target defined with *C*, so the resulting error can include a change in weighting target. Restriction has its own target.

Figure 1 shows the ordering assumed in the simulation. For a causal interpretation, the strategies and their permitted start times would need to be defined, patients with the same history would need access to both strategies, and recorded histories would need to capture the common causes of initiation and survival. Consistency would require comparable treatment versions within a strategy. Selection through survival and observation to *L* also needs justification if earlier treatment affects that selection. Estimation under censoring requires adequate follow-up support and conditional independence of loss to follow-up and survival. A comparison among observed survivors does not identify the effect of assigning treatment at diagnosis. We interpret the clinical estimates as associations.

**Fig. 1.**
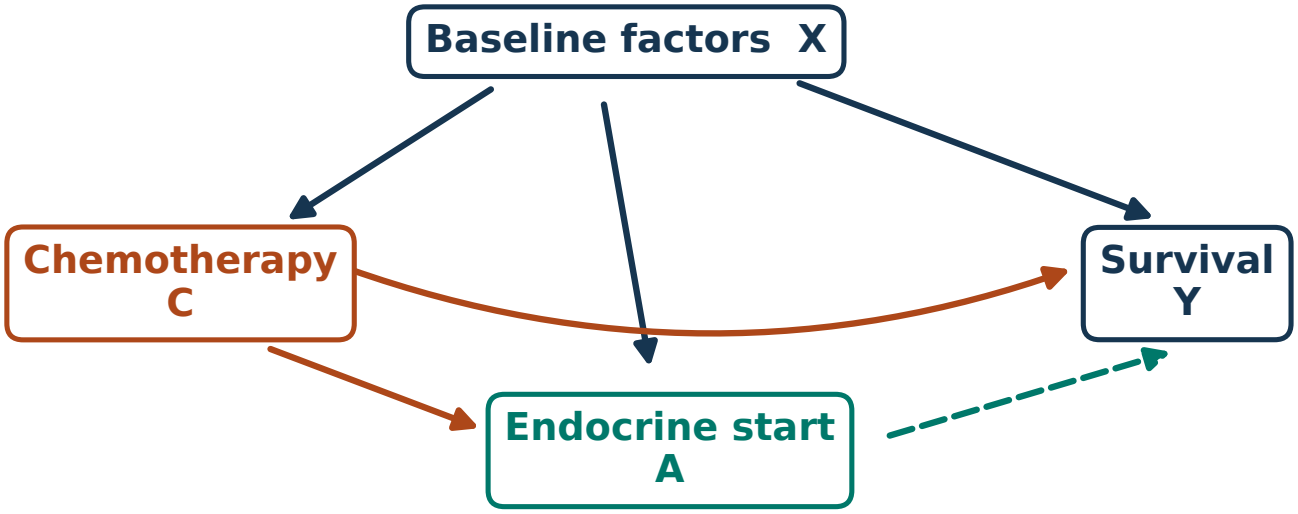
Assumed ordering among simulated landmark survivors. Baseline factors influence both treatments and survival. The path *A ← C → Y* remains open after adjustment for *X* alone. The dashed arrow is absent under the null. The diagram omits censoring and does not impose this order on clinical records

### 2.2 Unresolved histories and changes of group

For each patient let *c*_*i*_ indicate a documented early chemotherapy start and *u*_*i*_ an unresolved history. They cannot both equal one. All remaining histories are provisionally negative. Let *a* be the recorded initiation vector and *z* a proposed replacement. Only indices in a specified set *E* may change. We count each patient who changes groups once. In the application, *E* comprises first recorded endocrine starts in (*L* − *w, L* + *w*]. A change represents crossing the cutoff, with the cohort and all covariates fixed. It does not model a shift in the landmark itself.

For propensity scores *p*_*i*_, put *w*_1*i*_ = *z*_*i*_(1 − *p*_*i*_) and *w*_0*i*_ = (1 − *z*_*i*_)*p*_*i*_. For completed history *y* the gap is

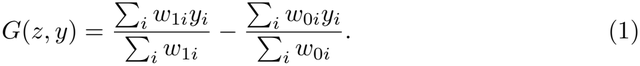

We exclude chemotherapy from the model used to assess chemotherapy imbalance. The bounds describe the possible differences in this cohort and have no sampling interpretation. When unresolved values can vary independently, the maximum in Eq. (1) assigns *y*_*i*_ = *c*_*i*_ + *u*_*i*_*z*_*i*_ and the minimum assigns *c*_*i*_ + *u*_*i*_(1 − *z*_*i*_). An unresolved start increases the difference in group 1 and decreases it in group 0. With group labels fixed, the largest increase from up to *k* additional missed chemotherapy starts among presumed negatives is the sum of the *k* largest positive signed weights available, or all such weights if fewer exist.

We next allow changes in *A* instead of additional missed chemotherapy starts. For an initially negative gap and threshold *t*, define

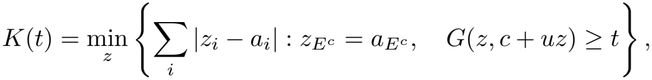

where products of vectors are componentwise. An empty feasible set gives *K*(*t*) = *∞*. For example, *K*(0) is the fewest changes that could eliminate a negative difference. Even when probabilities are held fixed, moving a patient requires recalculating both group denominators. Refitting also changes the probabilities.

### 2.3 Excluding a threshold after refitting

For a fixed full-rank design matrix *X* with intercept and rows 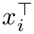, write *p*_*i*_(*b*) = expit 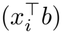. Assume both arms remain nonempty and the unpenalized logistic fit exists for the assignments being tested. At its solution *X*^*⊤*^(*z* −*p*) = 0. The intercept equation makes the two denominators in Eq. (1) equal to *M* = *z*^*⊤*^(1 − *p*) *>* 0. For any vector *λ*, write 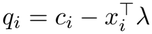. At the solution,

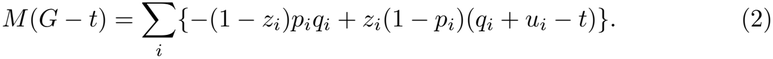

Subtracting *λ*^*⊤*^*X*^*⊤*^(*z* − *p*) leaves the contrast unchanged and makes it possible to bound the expression over many assignments at once.

To see when refitting matters, let *b*_*a*_ denote the original fit. At those coefficients the score for a proposed assignment is

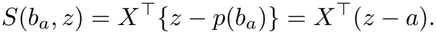

Thus the original fit remains optimal exactly when reclassification preserves the sums of all design columns among initiators. For example, exchanging the labels of two patients with identical design rows preserves the fit even if their chemotherapy histories differ. Exchanging patients of different ages preserves the number of initiators but changes the score for age. Online Resource 1 gives the argument and a consequence for assessing a set of allowed changes.

#### Threshold exclusion

Enclose the possible coefficient vectors in rectangular regions, which we call boxes. Within each box replace each summand in Eq. (2), separately for *z*_*i*_ = 0, 1, by an affine upper bound in *b*. At each vertex sum the bounds for the recorded labels and add the *k* largest positive increases from reclassifying eligible patients, or all positive increases if fewer than *k* exist. If every resulting value is negative, no assignment with at most *k* changes reaches *t*.

Selecting the largest gains under a limit on the number of changes is a standard operation in robust optimization (Bertsimas and Sim 2004). Here the difficulty is that each assignment ordinarily has a different fitted coefficient vector. Equation (2) lets us construct bounds that apply across assignments in the same region. For a fixed assignment the sum of affine bounds attains its maximum at a vertex. At a vertex each change contributes a separate increase, so selecting the largest positive increases maximizes the bound there. Once all assignments with at most *k* changes have been excluded, a feasible assignment with *k* + 1 changes proves minimality. Online Resource 1 gives the coefficient enclosure, local Taylor bounds, proof and a separate exact calculation for saturated categorical designs.

The implementation searches for a feasible assignment and then tests whether fewer changes could suffice. Failure to complete this second step leaves the answer unresolved. A search limit cannot establish impossibility. We distinguish these outcomes throughout.

## 3 Simulation study

### 3.1 Design

We designed one experiment to test whether the algorithm finds the minimum number of reclassifications and another to measure survival estimation error under known treatment effects. We report Monte Carlo uncertainty separately from clinical sampling uncertainty (Morris et al. 2019).

For the threshold experiment we generated 20 cohorts of 120 patients in each of five settings. These included categorical predictors, independent or correlated continuous predictors, a group of nine initiators and near-separation. In each cohort, eight patients could change groups and three chemotherapy histories were unresolved. We evaluated thresholds of −20, −10, −5 and 0 percentage points. For each dataset we enumerated all 2^8^ assignments and 2^3^ completions. We used integer arithmetic for the saturated categorical model and an independent numerical root solver for the continuous designs. Three fixed pairs with opposite labels and linearly independent covariate rows ensured a finite logistic fit for every assignment.

We first bounded the curvature of the logistic function over its entire domain. If this was inconclusive, we repeated the search after orthogonalizing the predictors. We then used tighter bounds based on the range of each linear predictor. Finally, we checked whether zero, one or two changes would suffice. We also tested the search with tighter bounds alone in 36 larger cohorts with 600 to 6,000 patients and 10% of patients eligible for reclassification. The two thresholds were −20 and 0 percentage points. Full enumeration was impractical. The categorical designs provided an independent reference.

In the survival simulations, baseline factors influenced chemotherapy, endocrine initiation and death. Chemotherapy preceded endocrine initiation by construction. We varied its effect on the log odds of initiation from zero to half and then all of the calibrated value (−1.309). The endocrine coefficient in the discrete death model was zero or −0.352. We calibrated the nonzero scenario to observed deaths and early censoring over 730 days in the restricted breast cancer cohort. These observed proportions are distinct from mortality risks under complete follow-up. Online Resource 1 describes the recalibration from an earlier analysis.

At each combination of sample size (559 or 1,118), sequencing strength and treatment coefficient we generated two independently seeded batches of 500 datasets. We report the second batch in the main comparison and both in Online Resource 1. For samples of 100 and 200, we generated two batches of 1,000 per scenario. At 559 patients we also varied the covariate distribution, timing of death or censoring, the strength of sequencing, the prognostic information in chemotherapy, and dependence between death and censoring. We used common random numbers for paired comparisons across these variants.

For each dataset we contrasted the fitted RMST difference with a weighted mean of the true individual conditional differences. Omission and adjustment shared the full-cohort target. Restriction used the overlap population remaining after restriction. We counted failed fits and did not replace the affected datasets. Our principal summaries were mean error and root mean squared error (RMSE) among successful fits.

### 3.2 Estimation

We fitted the propensity model on the analysis cohort and formed inverse censoring weighted pseudo-outcomes by integrating the inverse estimated probability of remaining uncensored over observed follow-up, with that probability bounded below by 0.10. We used a discrete censoring model in the simulations and a piecewise exponential model for the clinical records. Regression of restricted survival time on baseline characteristics provides a way to estimate conditional means (Tian et al. 2014). We fitted separate ridge regressions to the pseudo-outcomes in each treatment group. We trained the censoring and outcome models outside each held-out fold and used nested splits to construct the training responses. We combined the predictions with overlap-weighted residuals. Online Resource 1 gives the estimating equation. Previous work has examined overlap weighting for restricted means under right censoring (Cao et al. 2025).

We used OpenAI ChatGPT to assist with literature searches, code development, mathematical derivations, numerical checks, figures and drafting. Earlier manuscript preparation also involved Anthropic Claude for organization and editing.

### 3.3 Results

The initial procedure resolved 368 of 400 comparisons. Tighter bounds resolved another 24, and direct checks of up to two changes resolved three more. All 395 results agreed with exhaustive enumeration. The five remaining comparisons involved near-separation. Each cohort contributed four comparisons on the same patients.

In larger cohorts, the search with tighter bounds resolved all 24 comparisons with independent continuous predictors, 23 of 24 with categorical predictors and 9 of 24 under near-separation. All 23 results for categorical predictors agreed with the separate exact calculation. We lacked an independent reference for the minimum in the larger continuous designs.

In the survival simulations, the three included baseline terms were balanced to numerical precision after overlap weighting. At *n* = 559 under the null, omitting chemotherapy left a mean weighted chemotherapy gap of −27.75 percentage points at full sequencing strength across both batches. In the second batch, omission yielded an apparent gain of 10.95 days, compared with 0.62 days after adjustment (Table 2). With a nonzero effect the mean full-cohort target was 14.94 days and the mean estimates were 24.66 and 15.05 days. The restricted target was 9.80 days and its mean estimate was 10.51 days.

**Table 2.** Mean error and root mean squared error in days under the null with calibrated sequencing.

|  | Omission |  | Adjustment |  | Restriction |  |
| *n* | Mean | RMSE | Mean | RMSE | Mean | RMSE |
|---|---|---|---|---|---|---|
| 100 | 18.78 | 62.55 | 6.00 | 69.51 | -1.19 | 97.40 |
| 200 | 13.57 | 40.25 | 2.15 | 40.20 | -0.10 | 50.45 |
| 559 | 10.95 | 22.72 | 0.62 | 21.43 | 0.40 | 23.19 |
| 1118 | 10.26 | 17.13 | -0.14 | 14.13 | -0.82 | 16.34 |

The first two rows pool 2,000 datasets per row. One restricted fit failed in the displayed 100-patient scenario. The last two rows use 500 datasets each from the second batch. Restriction changes the population. The true difference is zero in every row.

At *n* = 100, adjustment reduced mean error by 12.78 days (Monte Carlo standard error 1.16) but increased RMSE by nearly seven days. At *n* = 200 the corresponding reduction was 11.42 days (0.56), with little change in RMSE. Two of 72,000 small-sample attempts failed, both after restriction at *n* = 100 with fewer than ten patients in one arm.

The association between chemotherapy and prognosis explained much of the error under omission (Fig. 2). Removing the chemotherapy term from the death model reduced the mean difference in errors between omission and adjustment to 0.22 days (Monte Carlo standard error 0.31). Doubling the coefficient increased it to 28.43 days (0.35). When death and censoring shared an unmeasured risk factor, the adjusted estimator retained a mean error of 4.85 days.

**Fig. 2.**
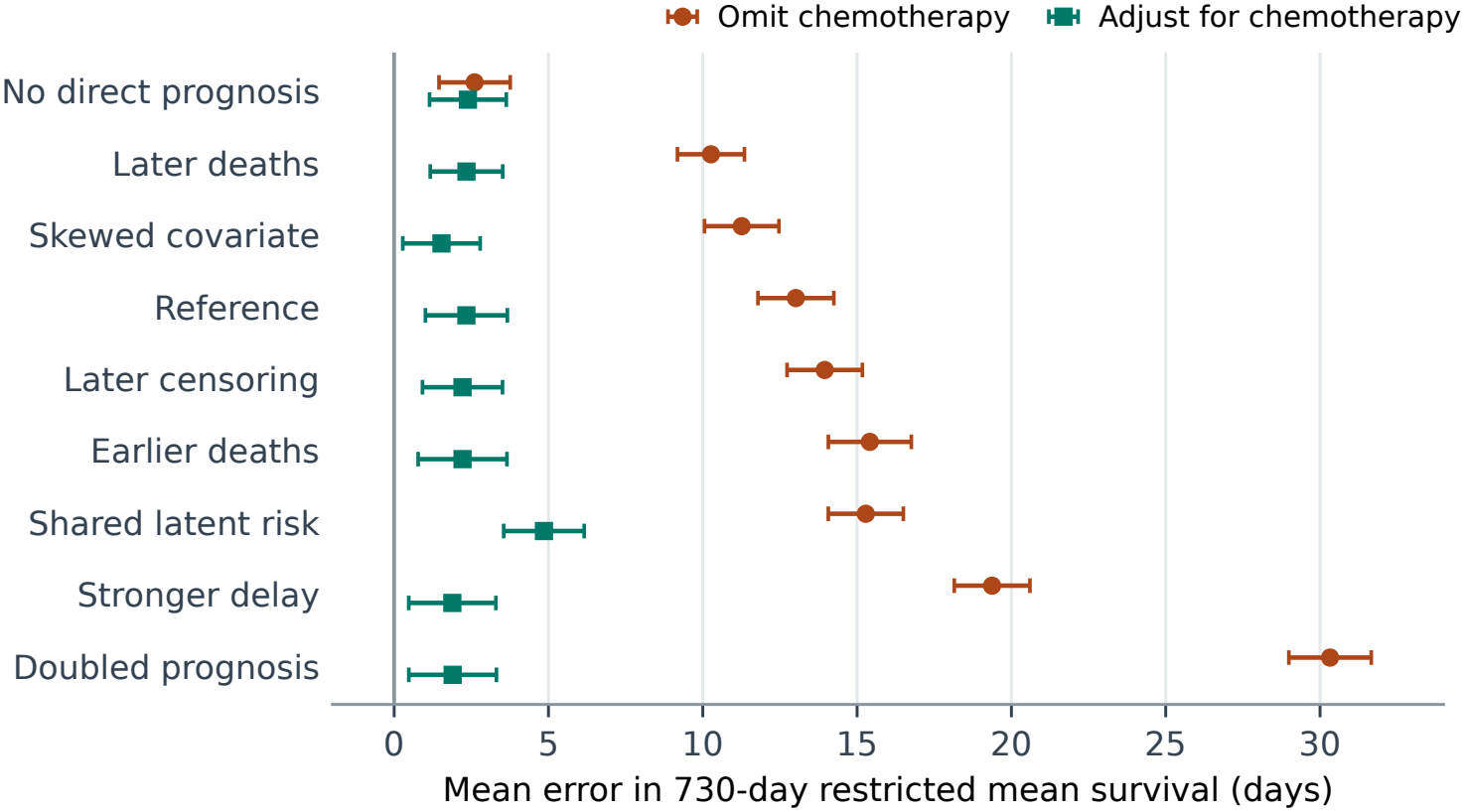
Mean error under the null at 559 patients in nine simulation settings. Circles show omission and squares show adjustment. Bars extend 1.96 Monte Carlo standard errors on either side of each mean across 1,000 datasets. The prognosis settings vary the direct chemotherapy term in the death model

In a paired recording experiment, we masked the same number of chemotherapy starts within each dataset, approximately one quarter of the true early starts. After restriction, mean error was 12.28 days when missing starts concentrated among endocrine non-initiators, 7.71 days under uniform masking and 0.32 days when they concentrated among initiators. Thus the distribution of missing starts across groups mattered even when exactly the same number of patients entered the restricted cohort in error.

## 4 Breast cancer application

### 4.1 Treatment records

We used de-identified records from The Cancer Genome Atlas Breast Invasive Carcinoma project (TCGA-BRCA) and the University of California, Santa Cruz Xena platform (Cancer Genome Atlas Network 2012; Goldman et al. 2020; Liu et al. 2018). We required internally consistent receptor results, positive estrogen or progesterone receptor status, and negative human epidermal growth factor receptor 2 status. We used vital status and times to death or last contact to define follow-up. The analysis included 559 patients.

Earlier work used TCGA-BRCA to study individual treatment effects across breast cancer subgroups (Krikun 2026). A related reanalysis examined whether the available outcome information supported models for a comparison of chemotherapy initiation by day 90 (Fahmy, Krikun and Alkhateeb, medRxiv preprint, 2026, https://doi.org/10.64898/2026.09.29.26364358). The present analysis uses the same source cohort to ask how uncertain dates affect the balance of chemotherapy histories when the groups are defined by whether endocrine therapy began by day 180. These analyses may include some of the same patients and provide no independent validation of one another.

Of 194 endocrine initiators, 51 had a recorded early chemotherapy start. Among 365 non-initiators, 221 had such a start. Chemotherapy preceded endocrine therapy for 43 of the 51 patients with both starts, the dates coincided for six and endocrine therapy came first for two. A chemotherapy indicator based on the same cutoff therefore cannot be assumed to precede endocrine initiation for every patient.

### 4.2 Sensitivity to incomplete histories and uncertain dates

In the full cohort we estimated initiation probabilities from age and diagnosis year, replacing one missing year by the median. The weighted chemotherapy difference was −25.47 percentage points when only documented starts counted. Timing was unresolved for five initiators and eleven non-initiators. Allowing all assignments of those histories gave bounds of −28.10 to −22.05 points (Fig. 3). With group labels fixed, at least 38 additional missed chemotherapy starts among presumed negatives would be needed for the gap to reach zero. Treating all absent records as unresolved instead gave bounds of −67.06 to +41.64 points.

**Fig. 3.**
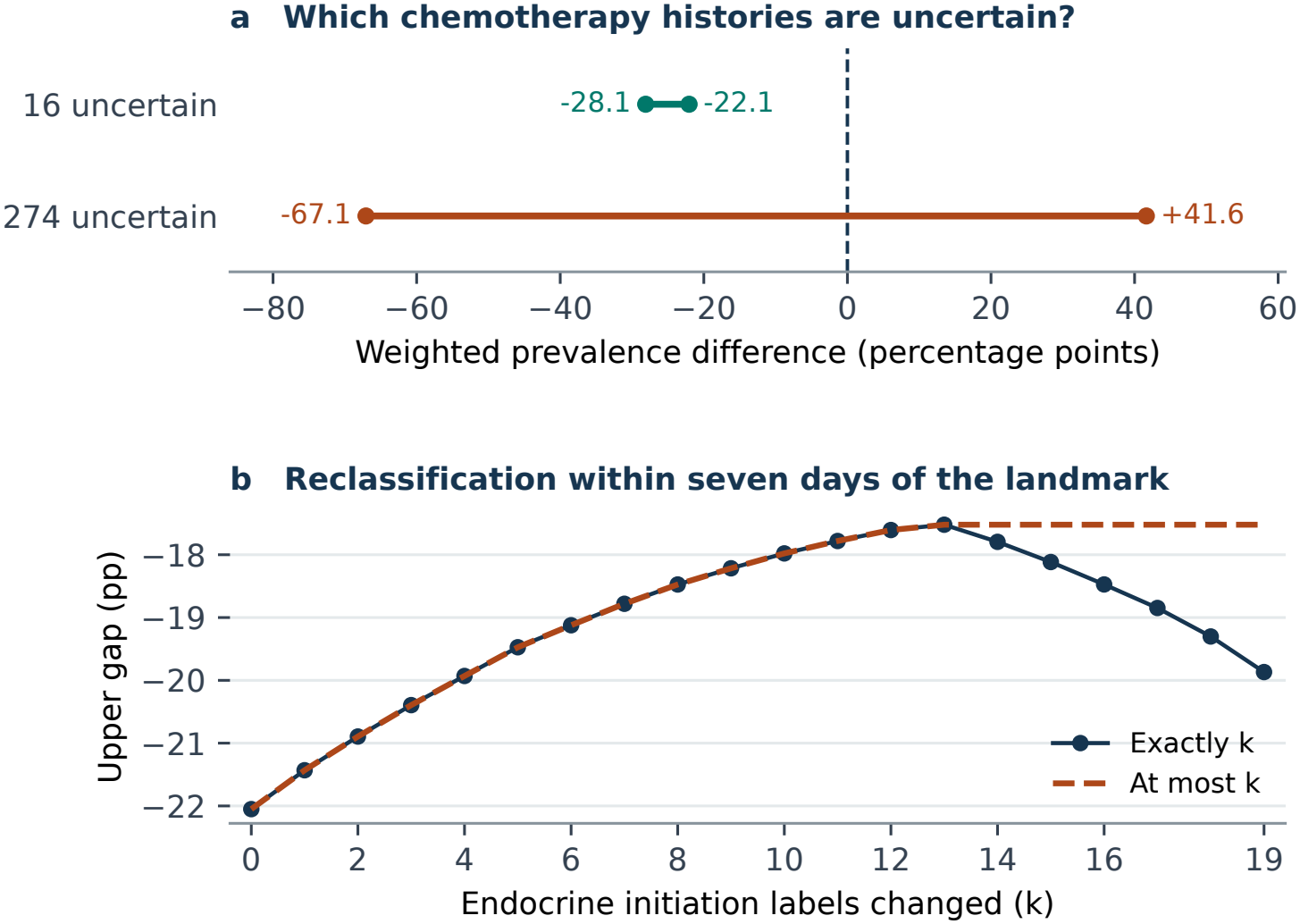
Sensitivity of chemotherapy prevalence differences in TCGA-BRCA. Panel a shows attainable endpoints under two documentation assumptions. Panel b allows 16 unresolved histories and refits probabilities for all assignments of 19 endocrine labels near day 180. Circles give the highest gap at exactly *k* changes. The dashed line gives the highest gap with at most *k* changes. Units are percentage points (pp)

We next allowed endocrine initiation status to change while retaining the 16 unresolved chemotherapy histories. For starts within 30 days of the landmark, 52 changes sufficed to reach zero with fixed propensity scores. After refitting, the maximum was approximately −3.21 percentage points even with all 84 patients eligible for reclassification. Table 3 gives the minimum counts across windows and thresholds.

**Table 3.**
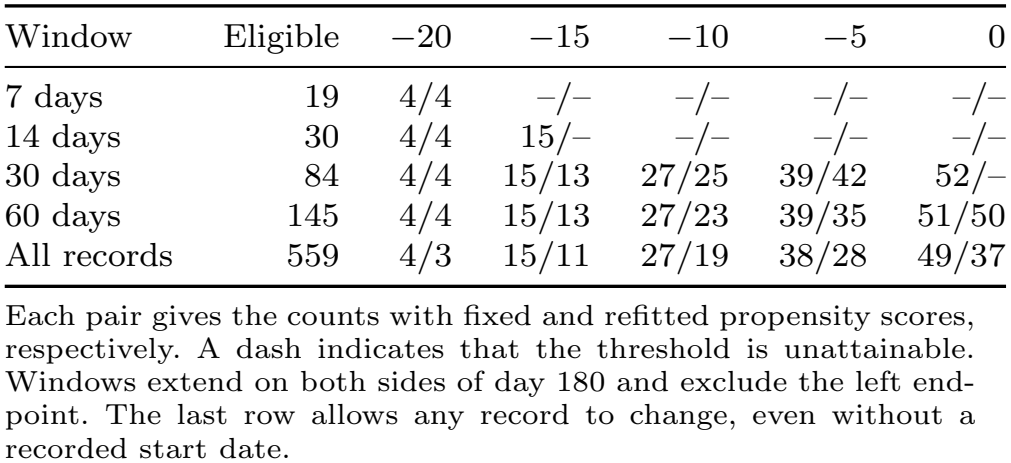
Minimum number of endocrine therapy reclassifications needed to reach each prevalence difference (percentage points)

### 4.3 Survival after restriction

Of 287 patients without a documented early chemotherapy start, we excluded the 16 with uncertain timing. The remaining 271 included 13 patients who started chemotherapy after the landmark. We knew the original full-cohort findings and group-specific death counts when considering restriction. The revised analysis was exploratory.

Six of 138 initiators and ten of 133 non-initiators died by 730 days after the landmark. Another 82 and 65, respectively, were censored early. The age- and diagnosis-year-adjusted RMST difference was 39.8 days (95% percentile bootstrap interval −14.1 to 95.1) using 2,000 patient resamples with model refitting. The weighted standardized difference in recorded nodal status remained −0.28.

We could not establish whether pathological stage and nodal assessments preceded treatment. An expanded model using these variables exhibited quasi-complete separation, which precludes a finite unpenalized logistic maximum likelihood estimate (Albert and Anderson 1984). We detected separation in 1,590 of 2,000 resamples. Penalized sensitivity analyses yielded differences from 60.0 to 67.0 days, with every interval including zero (Online Resource 1). These models change both the adjustment set and the weighting population.

## 5 Discussion

Treatment dates affected two decisions in these records. If the 16 explicitly uncertain chemotherapy histories were the only ambiguity, the difference in chemotherapy prevalence persisted after refitting even when every endocrine start within 30 days of the landmark could cross it. If every absent chemotherapy record could represent an early start, either direction was possible without changing any endocrine label. Resolving the meaning of an absent record may therefore be more informative than refining already documented dates.

Table 3 illustrates why fixing the probabilities can be misleading in either direction. Within 30 days of the landmark, the threshold of −10 percentage points required 27 changes with fixed probabilities and 25 after refitting. At −5 points the ordering reversed, with 39 and 42 changes, respectively. At zero, 52 changes sufficed with fixed probabilities, whereas even allowing all 84 eligible records to change could not eliminate the gap after refitting. The means of the included covariates balance at each finite unpenalized logistic fit (Li et al. 2018), but the redistribution of weight depends on the covariates of the patients who change groups. A calculation with fixed probabilities therefore supplies neither a general upper nor a general lower bound on the refitted count.

The simulations explain why balance on recorded baseline factors can coexist with an apparent survival advantage. Chemotherapy changed the probability of endocrine initiation and predicted survival. Its omission left different prognostic histories in the two groups. The error diminished when the prognostic term was removed. Even at a fixed number of missing records, preferential loss in one group changed which patients entered the restricted cohort. A useful check of source records should therefore sample both groups and distinguish an absent treatment from a missing date.

There are two distinct reasons to review the records. A validation sample could estimate error rates for a subsequent misclassification analysis (Braun et al. 2017). Alternatively, investigators could check whether the registry distinguishes a confirmed absence of chemotherapy from a missing treatment form. The minimum count describes what is possible under a specified rule for missing forms. It gives no estimate of how frequently dates are recorded incorrectly. Likewise, an interval for a treatment effect under unmeasured confounding (Dorn and Guo 2023) would answer a different question from the range of chemotherapy prevalence differences attainable here.

For each study, investigators should first specify the treatment decision and the population eligible to make it. When a second treatment clearly precedes that decision and adequate overlap remains, explicit adjustment can retain a full-cohort question. Restricting eligibility may be clinically appropriate if the question concerns patients without prior treatment. When starts overlap or ordering varies, a longitudinal comparison of explicit treatment strategies may be needed. If prior treatment affects later confounders, marginal structural models offer one approach, provided that treatment histories and time-varying covariates are adequately observed (Robins et al. 2000). Coding all treatment by the landmark as baseline exposure risks conditioning on later events.

The restricted analysis illustrates the cost of changing eligibility. Only 16 deaths occurred in the two groups combined during the two-year horizon. With so few events, the positive point estimate and the wide interval can coexist even if the restriction reduces imbalance in chemotherapy history. Overlap weighting reduces the influence of extreme propensity scores (Li et al. 2019; Cao et al. 2025), but cannot recover follow-up lost to censoring or balance an omitted measure of disease severity.

The survival results have several limitations. The simulation imposed treatment ordering and simplified follow-up. The clinical cohort had few observed deaths, frequent early censoring and incomplete information on disease severity at initiation. Eligibility may depend on the completeness of records accumulated after the landmark. Survival differences across specifications cannot quantify the amount of confounding removed. The observed interval permits both shorter and longer survival among initiators.

The sensitivity calculation conditions on the observed cohort and the chosen set of editable records. Its bounds concern treatment prevalence, without assigning probabilities to recording errors. They do not bound survival bias. The search for a minimum can remain inconclusive near separation, and its vertex count grows exponentially with the number of fitted coefficients. The larger experiments varied cohort size with three coefficients throughout. Independent verification of optimality was limited to small or specially structured designs.

Before interpreting a landmark comparison, investigators should report how they established treatment order, how they classified absent records and how many reclassifications could change the direction of the observed imbalance.

## Supplementary information

Online Resource 1 contains mathematical proofs, simulation and estimation details, additional numerical results and sensitivity analyses. Online Resource 2 provides analysis code, numerical summaries and figure sources.

## Acknowledgements

The results are based in part on data generated by The Cancer Genome Atlas Research Network. We thank the participants and contributing centers.

## Statements and Declarations

### Funding

The authors received no funding for this study.

### Competing interests

The authors declare no financial or non-financial competing interests.

### Ethics approval

This study used only publicly available, de-identified data from The Cancer Genome Atlas and simulated data. No separate research ethics board review was required for this secondary analysis.

### Consent to participate

No new consent was required for this secondary analysis. The authors had no contact with participants.

### Consent for publication

The article and supplementary materials contain no identifiable participant information.

### Data availability

The underlying cancer records are available through the Genomic Data Commons (https://portal.gdc.cancer.gov/) and UCSC Xena (https://xenabrowser.net/). Online Resource 1 describes cohort construction. Individual records are not redistributed.

### Code availability

Online Resource 2 contains the analysis scripts and instructions for obtaining the external clinical data and configuration files.

## Notes

### Competing Interest Statement

The authors have declared no competing interest.

### Author Declarations

This study involved secondary analysis of publicly available, de-identified data from The Cancer Genome Atlas (TCGA) and simulated datasets. No separate institutional research ethics board review or additional informed consent was required. The researchers had no direct contact with participants and did not collect identifiable personal information.

