## supplementary for "Sensitivity of landmark treatment comparisons to uncertain dates under refitted overlap weights"

Elena Krikun and Abedalrhman Alkhateeb
Department of Computer Science, Lakehead University, Thunder Bay, Ontario, Canada
Correspondence to Elena Krikun, ekrikun@lakeheadu.ca

#### 1 Fixed probabilities and incomplete histories

This resource gives proofs, implementation details and additional experiments. Let $a$ denote the original binary vector of endocrine initiation labels and $z$ a possible replacement. Only patients in $E$ may change label. Let $c$ and $u$ be disjoint indicators for known positive and unresolved chemotherapy histories. For fixed $z$ and fitted probabilities $p$ define

$$s_i = \frac{z_i(1-p_i)}{\sum_j z_j(1-p_j)} - \frac{(1-z_i)p_i}{\sum_j (1-z_j)p_j}.$$

We assume both denominators are positive. With $D = \sum_i s_i c_i$, the exact lower and upper endpoints are

$$D + \sum_{i:u_i=1} \min(0, s_i), \qquad D + \sum_{i:u_i=1} \max(0, s_i).$$

Each endpoint is attained by choosing each unknown separately. If up to $k$ additional starts may be missing among presumed negatives, extend the lower endpoint by the $k$ most negative available weights and the upper by the $k$ most positive, using fewer when appropriate. Exchanging a selected gain for a larger unselected one proves optimality. Both endpoints are attainable, although interior values need not be. This argument requires that completing $C$ does not change the weights.

##### 1.1 An exact threshold test for fixed propensity scores

Keep $p$ fixed but allow changes in $z$, recomputing both denominators. We test $G \geq t$ with $-1 \leq t \leq 0$ and $k$ smaller than either original group size. Complete each uncertain history by its final group label. Moving a known positive from group 1 to 0 cannot raise the gap. Nor can moving a known negative from 0 to 1. Undoing any such changes preserves feasibility when the number of changes is bounded.

Denote the original weighted masses in cells $(1, 1), (1, 0), (0, 1), (0, 0)$ of group and completed history by $a_1, b_1, c_0, d_0$. For known positives moving into group 1 let the count and sum of probabilities be $i, x$. For known negatives moving out let them be $j, y$. Among uncertain histories the corresponding inward and outward counts are $r, s$, with summed probabilities $v, w$. Set $q = v - w$. The final cell masses are

$$A = a_1 + i - x + r - s - q, \quad B = b_1 - j + y, \quad C = c_0 - x, \quad D' = d_0 + y - q.$$

Decreasing $q$ increases both $A$ and $D'$ and cannot reduce the gap. Thus take the $r$ smallest and $s$ largest eligible probabilities in their respective uncertain classes. After clearing positive denominators the test becomes

$$AD' - BC - t(A + B)(C + D') \geq 0.$$

The determinant is affine in $x, y$ because the cross terms cancel. The remaining quadratic term is $-t(y-x)^2$. The resulting function is convex, so its maximum over the rectangle of possible summed-probability ranges is attained at a vertex. Each vertex is feasible by independently choosing the smallest or largest probabilities in each known class. Check at most four corners for every feasible $i+j+r+s \leq k$. Sorting costs $O(n \log n)$ and there are at most $(k+1)^4$ count combinations. This reduction does not justify dropping those same moves after refitting.

### 2 Refitting the logistic model

Write $X$ for the fixed full-rank design with intercept, $p_i(b) = \operatorname{expit}(x_i^\top b)$ and $S(b, z) = X^\top(z - p(b))$. A finite unpenalized optimum solves $S = 0$. At a root, the two group masses equal $M = z^\top(1-p)$ by the intercept equation. With $y = c + uz$ and arbitrary multiplier $\lambda$,

$$
\begin{aligned}
M(G-t) &= (z-p)^\top y - tM - \lambda^\top S(b,z) \\
&= \sum_i [-(1-z_i)p_i q_i + z_i(1-p_i)(q_i + u_i - t)], \quad q_i = c_i - x_i^\top \lambda.
\end{aligned}
$$

The equality need only hold at a root. Off the root, we bound the second line. A penalty, out-of-fold propensity estimate or missing intercept can invalidate the identity.

#### 2.1 When do the two calculations agree?

Let $b_a$ be the finite estimate for the recorded labels. Subtracting the log likelihood for $a$ from that for $z$ cancels the log partition terms, leaving

$$
\ell(b; z) - \ell(b; a) = b^\top X^\top(z-a).
$$

If $X^\top(z-a) = 0$, the two objective functions coincide. Conversely, if both are maximized at $b_a$, subtracting their score equations gives $X^\top(z-a) = 0$. Full column rank ensures uniqueness, and the expit function is strictly increasing, so equality of all fitted probabilities is equivalent to equality of coefficients. This result concerns the fitted model. The contrast may still change because the labels in the numerators and denominators change.

For a fixed limit $k$, suppose that every allowed assignment with at most $k$ changes preserves $X^\top a$. Then the fixed and refitted calculations use identical probabilities for each such assignment and agree on attainability at that limit for every threshold. This can occur under a rule allowing only exchanges within identical design rows. With an intercept, any single change violates the condition. Failure of the condition alone says nothing about the direction or magnitude of the difference between minimum counts.

#### 2.2 Enclosing the roots

Take a compact box centered at $b_0$. If $(b-b_0)^\top S(b,z) < 0$ on its boundary for every allowed $z$, the constrained maximum for each $z$ is interior. Indeed, the derivative toward the centre is positive at every boundary point. The log likelihood is strictly concave by full rank and positive Bernoulli variances at finite coefficients. An interior stationary point is therefore the unique finite global maximum.

On a face patch let $o = x_i^\top b_0$ and $d = x_i^\top(b-b_0) \in [l,h]$. The two possible contributions are

$$
f_0(d) = -d\ \operatorname{expit}(o+d), \qquad f_1(d) = d\ \operatorname{expit}(-o-d).
$$

An initial bound maximizes products treating the probability and displacement intervals separately. A tighter calculation preserves their dependence. Let $\Omega(s)$ be the positive root of $w + \log w = s$. The respective maxima occur at the following values clipped to $[l, h]$,

$$-1 - \Omega(o - 1), \qquad 1 + \Omega(-o - 1).$$

For $f_1$ the derivative has the sign of $1 + \exp(-o - d) - d$, strictly decreasing through zero. Reflection of $o, d$ gives the other result. Add the row maxima at recorded labels and the largest positive gains for at most $k$ eligible reclassifications. Individual maxima may occur at different points, so this is an upper bound. Bisect the longest free edge if the patch is inconclusive.

#### 2.3 Excluding a box

In a subbox with midpoint $m$ and half-widths $h$, set $r_i = |x_i|^\top h$, $a_i^* = x_i^\top m$, $p_i^* = p_i(m)$ and

$$P_i(b) = p_i^* + p_i^*(1 - p_i^*)x_i^\top(b - m).$$

Taylor's theorem gives $|p_i(b) - P_i(b)| \leq e_i$ with $e_i = 0.049r_i^2$ since the absolute second derivative of the logistic function is bounded by $1/(6\sqrt{3})$. For a tighter local bound, let $s_i^*$ be $\log(2 + \sqrt{3})$ clipped to $[\max(0, |a_i^*| - r_i), |a_i^*| + r_i]$. Put $v_i = \text{expit}(s_i^*)$. The absolute curvature at absolute predictor $s$ is $v(1 - v)(2v - 1)$ for $v = \text{expit}(s)$. Its maximum for $v \geq 1/2$ occurs at $(3 + \sqrt{3})/6$, which proves validity of

$$e_i = \{\tfrac{1}{2}v_i(1 - v_i)(2v_i - 1) + 10^{-12}\}r_i^2.$$

For a common multiplier throughout this box, write $d_i = q_i + u_i - t$. Affine upper bounds for the two label choices are

$$L_{i0}(b) = -P_i(b)q_i + e_i|q_i|, \qquad L_{i1}(b) = (1 - P_i(b))d_i + e_i|d_i|.$$

At each vertex $b$, sum $L_{i,a_i}(b)$ and add the $k$ largest positive values of $L_{i,1-a_i}(b) - L_{i,a_i}(b)$ on $E$, using fewer if necessary. A fixed assignment gives an affine function with maximum at a vertex. Maximizing over this finite set of assignments and vertices in either order gives the same result. Thus strictly negative values at all vertices of every covering box exclude the threshold.

#### 2.4 Search and stopping

We standardized the two nonconstant columns before fitting. At a proposed assignment, define $V = \text{diag}\{p_i(1 - p_i)\}$ and use $\lambda_* = (X^\top V X)^{-1}X^\top V[c + z(u - t)]$. For a fixed limit on changes the candidate search alternates refitting with selection of up to $k$ positive gains $(1 - 2a_i)[q_i + (u_i - t)(1 - p_i)]$ from the original labels. We retained the best objective over at most 15 iterations. A binary search for the smallest feasible number of changes uses this heuristic. Only verification of a feasible example and exclusion of all smaller numbers of changes establish minimality. If the search finds no example, impossibility requires exclusion through the entire eligible count.

For a candidate fit $b_*$ at the proposed limit, the box search tries $\lambda_* + \alpha(b_* - m)$ with $\alpha$ in $\{0.35, 1, 0, 4, 30\}$ and additionally 0.1 in the revised search. A box is excluded as soon as one multiplier gives a strictly negative upper bound at all its vertices. The original and revised half-widths were 2 and 5. The original clinical search used the product and global curvature bounds. Its upper limit on the number of changes tested was 100 or the number eligible, whichever was smaller. Every reported unattainable clinical threshold covered the entire eligible set.

In each phase of the simulation study, if a region required further subdivision after more than 2,000 regions had been examined, we stopped the search. We stopped if the largest half-width of a region still requiring subdivision fell below $10^{-8}$ without exclusion. We required upper bounds below $-10^{-7}$ in double precision. These are numerical checks without directed rounding. The procedure need not terminate with a decision, particularly near equality. A $p$-coefficient model has $2^p$ vertices. The implementation tested three coefficients.

### 3 Benchmarks and exact categorical reference

In a saturated model with three strata of equal size $m$, let $h$ subjects in a stratum have final label 1. With both labels present the fitted probability is $h/m$. The contribution to $100mM(G - t)$ from this stratum is

$$100\{mz^\top c - h \sum c_i + (m - h)z^\top u\} - 100th(m - h),$$

where all sums and vectors on the right are stratum-specific. Given the numbers entering and leaving group 1, $h$ is fixed. For known positives, uncertain histories and negatives, the marginal values inside the braces are $m, m - h, 0$. Select incoming records in descending order and outgoing records in ascending order. For each cost retain the largest value over all feasible counts. Combine the three arrays by maximizing the sum over all splits of each total cost. Because fitted probabilities are stratum-specific, the first cost giving a nonnegative total is the exact minimum. The procedure takes $O(n + |E|^2)$ operations for these three strata. Integer arithmetic suffices for integer percentage-point thresholds.

#### 3.1 Simulation of label changes

We generated 20 datasets per design. The ordinary continuous predictors were independent standard normals $X_1, X_2$. In the correlated design the second became $0.99X_1 + 0.14X_2$. Categorical predictors were two indicators for three equal strata. Ordinary treatment probabilities were $\text{expit}(-0.25 + 0.5X_1)$. In the rare group design six additional records beyond the fixed pairs received treatment. In the near-separation design we replaced $X_1$ by $\text{sign}(X_1)(1 + |X_1|)$ and assigned treatment by its sign outside the pairs. The first three predictor rows were duplicated with opposite labels and were ineligible to change. Since these rows span the design, moving to infinity along any direction forces at least one pair's log likelihood to tend to minus infinity. The minimum over unit directions of the largest absolute projection is positive. Hence all allowed assignments have finite fits.

We generated a binary history with probability $0.65 - 0.34A$, masked three histories at random and allowed the last eight labels to change. When the first search was inconclusive, we repeated it after orthogonalizing the centered predictors by QR decomposition. We then applied the local bounds to any remaining cases. Checks for up to two changes compared the unchanged fit, individual changes and one proposed pair of changes. For the remaining cases, we enumerated assignments in order of increasing numbers of changes.

| Design | Initial | QR | Revised | Direct | Remaining |
| --- | ---: | ---: | ---: | ---: | ---: |
| Categorical | 80 | 0 | 0 | 0 | 0 |
| Independent | 80 | 0 | 0 | 0 | 0 |
| Correlated | 7 | 73 | 0 | 0 | 0 |
| Nine initiators | 80 | 0 | 0 | 0 | 0 |
| Near-separation | 47 | 1 | 24 | 3 | 5 |
| Total | 294 | 74 | 24 | 3 | 5 |

The first four numerical columns count cases resolved for the first time at each step. The final column counts cases requiring enumeration. We subsequently examined the 32 cases that remained unresolved after orthogonalization. Holding the search settings fixed, the original bounds resolved one case. Tightening only the radial bound gave the same result. The local curvature bound resolved 24 cases, both alone and in combination with the tighter radial bound. We selected these cases because they were difficult, so their resolution rate cannot be generalized to all cohorts.

#### 3.2 Larger cohorts and development history

For each size we generated three cohorts per design (categorical, independent, near-separation) and two thresholds per cohort. The fraction of uncertain histories was 2.5%. With the revised procedure alone, 14 of 18 comparisons were resolved at each of 600, 1,200, 3,000 and 6,000 patients. Median elapsed times per comparison, excluding reference calculations and including unsuccessful attempts, were 0.16, 0.17, 0.48 and 0.98 seconds, respectively, with seven concurrent workers. These are indicative timings. Increasing the limit to 10,000 regions per phase after inspecting the results resolved eight more comparisons. The categorical reference resolved one additional comparison. Seven remained unresolved. A second solver confirmed 38 feasible assignments within $9 \times 10^{-12}$ in prevalence units. This check verifies feasibility, not minimality.

Earlier development included 90 datasets and a correction to the handling of thresholds already met before reclassification. Results from a separate set of 100 cohorts motivated the tighter bounds. Forty additional control datasets with complete or quasi-complete separation were excluded before threshold analysis because the original finite logistic estimate did not exist. None contributes to the 400 comparisons in the main comparison.

### 4 Survival simulation and calibration

#### 4.1 Data-generating mechanism

For independent patients draw $X_1$ standard normal, $X_2$ Bernoulli with probability 0.45 and $X_3$ Bernoulli with probability $\text{expit}(-0.2 + 0.55X_1)$. Generate chemotherapy $C$ and endocrine initiation $A$ in that order. The respective log odds are

$$
\begin{aligned}
\eta_C &= -0.332798 + 0.70X_1 + 0.60X_3, \\
\eta_A &= -0.021863 - 0.25X_1 - 0.15X_2 - 1.309011sC, \qquad s \in \{0, 0.5, 1\}.
\end{aligned}
$$

For restriction require $C = 0$ and an independent Bernoulli indicator with probability $271/287$. This independence is a simulation assumption. The log odds of death and censoring per 73-day interval were

$$
\begin{aligned}
\eta_D &= -4.821781 + 0.45X_1 + 0.30X_2 + 0.50X_3 + 0.70C + \theta A, \\
\eta_G &= -2.429644 + 0.25X_1 + 0.20C + 0.344804A.
\end{aligned}
$$

Here $\theta = 0$ or $-0.352211$. Coefficients are rounded for display. In the reference design, event and censoring intervals were conditionally independent geometric draws, with death taking precedence in a tie. Follow-up ended after interval ten. Censoring at that endpoint did not count as early loss.

We calibrated the nonzero setting by numerical integration over baseline factors conditional on no chemotherapy and each initiation group. Target proportions for observed death and early censoring were $10/133, 65/133$ in non-initiators and $6/138, 82/138$ in initiators. For hazards $d, g$, the death probability through interval ten is $d\sum_{j=0}^{9}[(1-d)(1-g)]^j$. The early censoring probability is $(1-d)g\sum_{j=0}^{8}[(1-d)(1-g)]^j$. Averaging these probabilities preserves the distinction between recorded events and complete-follow-up risk. The nonzero scenario was illustrative. It was not a clinical estimate of treatment efficacy.

An earlier experiment used total deaths over available follow-up for a two-year calibration. That analysis yielded apparent gains of 20.0 and 18.4 days under omission at 559 and 1,118 patients. In a repeat analysis all 18,000 fits completed. Among 312 summary statistics available for comparison, 59 exceeded the original numerical tolerances, with a maximum absolute difference of 0.00134 days. No historical values were available for the twelve rows corresponding to half the calibrated sequencing coefficient. We kept that experiment separate. Calibration, nuisance estimation and inference changed together.

#### 4.2 Targets and departures from the reference model

Let $d_a$ be the death probability evaluated at treatment $a$. The conditional restricted mean in days is $73 \sum_{j=0}^{9} (1 - d_a)^j$. Within each simulated cohort we averaged the difference between these two means with weights $p(1 - p)$, where $p = \operatorname{expit}(\eta_A)$ is the generating probability. Restriction uses the same calculation on eligible observations only. For the null, all individual contrasts vanish.

We examined a standardized lognormal predictor with log standard deviation 0.65, death shapes 0.6 and 1.7, a 1.75-fold larger sequencing coefficient, death coefficients for chemotherapy of 0 and 1.4, censoring shape 1.7 and a shared risk factor. For hazard $h$ and shape $k$ we used survival through interval $j$ of $(1 - h)^{10(j/10)^k}$. This changes event timing at fixed survival at day 730. The shared factor added either $-0.9$ or 0.9 with equal probability to both log odds. We integrated over it for the target. This scenario changes marginal risks as well as dependence. Two batches of 500 replicates for each mechanism and effect gave 54,000 successful fits including the reference.

### 5 Estimation and numerical results

For observed time $U$, the continuous pseudo-outcome was

$$Y^* = \int_0^{\min(U,730)} \frac{dt}{\max\{0.10, \widehat{G}(t \mid A, W)\}},$$

where $\widehat{G}$ estimates censoring survival. In discrete time we used 73 times the sum of inverse probabilities of remaining uncensored at the start of each observed interval. Logistic censoring regressions in simulation used at most nine opportunities to censor, excluding the death interval. Quadratic penalty coefficients were 1 on slopes and 0.01 on the intercept centered at $-2.5$. Clinical censoring rates were constant on intervals ending at 180, 360, 540 and 730 days after the landmark. Slope penalties were 10 and interval log rate penalties were 0.5 around $\log(0.5)$ on an annual scale. Penalty coefficients here multiply one half the squared deviation in the negative log likelihood.

We assigned patients to five folds within treatment group. To predict outcomes for an outer fold we trained on the other four. For a training patient in fold $j$, we fitted the censoring model excluding both the outer fold and $j$. In each treatment group we regressed training pseudo-outcomes on the analysis covariates with ridge coefficient 10 in the normal equations, leaving the intercept unpenalized. We clipped predictions to $[0, 730]$. Write $\widehat{m}_{ai}$ for these predictions and $p_i$ for the propensity fitted to the entire analysis cohort. With $h_i = p_i(1 - p_i)$ the estimator was

$$\frac{\sum_i \left[ h_i(\widehat{m}_{1i} - \widehat{m}_{0i}) + A_i(1 - p_i)(Y_i^* - \widehat{m}_{1i}) - (1 - A_i)p_i(Y_i^* - \widehat{m}_{0i}) \right]}{\sum_i h_i}.$$

The clinical result averages 20 partitions. Bootstrap copies of one patient retained the same fold. Resampling used patient multiplicities, refitting all models in each draw. Tests that changed held-out outcomes checked prediction isolation with fixed folds. These tests do not address selection into the cohort. Each simulation fit used one partition. We rejected samples with fewer than ten observations in either arm. For a paired mean difference, the Monte Carlo standard error equals the standard deviation of the paired differences divided by the square root of the number of pairs.

Table S1: Mean errors in days at calibrated sequencing. Parentheses give Monte Carlo standard errors. A and B are independently seeded batches of 500 per row. Small samples pool two batches of 1,000. Each estimate uses successful fits only.

| $n$ | Batch | Effect | Omission | Adjustment | Restriction |
|---:|:---|---:|---:|---:|---:|
| 100 | Pooled | Null | 18.78 (1.33) | 6.00 (1.55) | -1.19 (2.18) |
| 100 | Pooled | Nonzero | 16.42 (1.28) | 7.70 (1.53) | -3.61 (2.08) |
| 200 | Pooled | Null | 13.57 (0.85) | 2.15 (0.90) | -0.10 (1.13) |
| 200 | Pooled | Nonzero | 15.86 (0.78) | 7.24 (0.90) | 1.80 (1.04) |
| 559 | A | Null | 11.69 (0.83) | 1.59 (0.91) | 1.14 (0.99) |
| 559 | A | Nonzero | 11.76 (0.83) | 2.36 (0.90) | 0.54 (1.06) |
| 559 | B | Null | 10.95 (0.89) | 0.62 (0.96) | 0.40 (1.04) |
| 559 | B | Nonzero | 9.72 (0.84) | 0.11 (0.87) | 0.71 (1.07) |
| 1118 | A | Null | 11.63 (0.61) | 0.91 (0.63) | -0.05 (0.73) |
| 1118 | A | Nonzero | 10.07 (0.59) | 0.91 (0.64) | 0.03 (0.68) |
| 1118 | B | Null | 10.26 (0.61) | -0.14 (0.63) | -0.82 (0.73) |
| 1118 | B | Nonzero | 10.32 (0.58) | 1.28 (0.61) | -0.20 (0.69) |

A score-only standard error was conservative in the initial recalibrated batch. Before the second batch we added an exploratory linearization with respect to case weights, holding folds fixed. For empirical-target coverage we also differentiated the simulated target. This requires knowledge of the generating distribution and does not yield a clinical interval. Under the calibrated null at $n = 559$, the second batch gave empirical-target coverage of 92.0%, 96.0% and 96.0% for omission, adjustment and restriction. The corresponding proportions with the lower limit above zero were 7.4%, 1.6% and 1.8%. The clinical intervals use patient bootstrap percentiles.

In small samples, both failed fits occurred after restriction at $n = 100$. In the calibrated null setting at this size, restriction left 3.3 deaths on average and at least one group had no deaths in 35.3% of datasets. Supplying the true censoring survival probabilities in a post hoc check reduced the adjusted mean error from 6.0 to 1.2 days but increased root mean squared error from 69.5 to 111.7 days.

### 6 Dating, recording and clinical sensitivity

#### 6.1 Missing chemotherapy starts

We explored recording errors in two ways. First we applied classification changes based on registry transition proportions conditional on the other treatment. In additional scenarios we masked 10% or 30% of true early starts in both groups, or 30% among endocrine non-initiators and 5% among initiators. Under the null at $n = 559$, coding these differentially masked records as negative gave mean errors of 8.43 days after adjustment and 13.44 after restriction. Excluding the identified ambiguous records instead gave 0.77 and 0.61 days relative to the original targets. Exclusion of known ambiguities does not address unflagged omissions.

Second, to distinguish the distribution of errors from their count, we masked a fixed number of early starts per replicate. Two independently generated sets of 500 replicates at $n = 559$ used the null and nonzero settings. We rounded 25% of the true count to the nearest integer and repeated the experiment at 10%. We allocated the masked count across groups using Fisher's noncentral hypergeometric distribution with relative weights of 1/8, 1 or 8 for initiators versus non-initiators. Ranks within groups were shared. We refitted the models and measured error against the original targets. Under the null at 25%, the proportion incorrectly included after restriction averaged 20.1% in all three allocations. Relative to uniform masking, concentrating missed starts among non-initiators increased mean error by 4.57 days (Monte Carlo standard error 0.25) for restriction and 2.26 (0.11) for adjustment.

#### 6.2 Clinical record definitions

We used the earliest recorded start of each treatment. A documented chemotherapy start by day 180 counted as positive. A history without such a start and explicitly flagged for incomplete timing counted as unresolved. Other records were presumed negative for early initiation, including recorded starts after the cutoff. This classification does not verify absence of treatment. Moving every recorded endocrine start 30 days earlier changed 44 labels, while moving them 30 days later changed 40. The corresponding counts within the restricted cohort were five and 15. Moving chemotherapy dates instead changed eligibility for three or seven patients. These deterministic shifts differ from allowing each eligible label to change independently.

In the full cohort, the maximum weighted difference with 37 additional missed chemotherapy starts was $-0.069$ percentage points. With 38 it was $+0.470$. Treating all 274 histories without a dated start as uncertain allowed either sign. The separate endocrine relabelling calculation retained only the 16 flagged uncertainties. Exhaustive refitting for the seven-day window gave a maximum of $-17.522$ points over 524,288 assignments. For 14 and 30 days, feasible examples and upper exclusions bracketed the maxima within $[-15.27310, -15.27209]$ and $[-3.21494, -3.21393]$ points. These are numerical bounds, not sampling intervals. Removing the record with missing diagnosis year preserved all 25 refitted threshold decisions.

#### 6.3 Clinical model sensitivity

For the restricted analysis we centered age at 55 years and divided by 10, and centered diagnosis year at 2005 and divided by five. Expanded adjustment added pathological stage, tumour, node and metastasis categories, nodal measurements and missingness indicators. We lacked reliable dates for those assessments. One missingness indicator was constant. We assessed separation by testing whether a bounded coefficient vector gave nonnegative signed margins for every record and a strictly positive margin for at least one. The expanded unpenalized result is retained below for reproducibility only. We examined three previously considered penalties without choosing among them on the basis of the survival estimate.

| Propensity model | Difference (days) | Lower 2.5% | Upper 97.5% |
| --- | ---: | ---: | ---: |
| Age and year | 39.82 | −14.10 | 95.14 |
| Expanded, unpenalized | 67.17 | −18.80 | 151.25 |
| Expanded, penalty 0.1 | 66.99 | −16.83 | 146.96 |
| Expanded, penalty 1 | 64.38 | −14.28 | 141.56 |
| Expanded, penalty 10 | 60.00 | −15.59 | 133.45 |

The maximum absolute weighted standardized difference across expanded terms increased from 0.054 to 0.145 across the three nonzero penalties. With age and year alone, changing the lower censoring survival bound from 0.05 to 0.20 changed the point estimate from 39.82 to 36.08 days. Including the 16 patients with uncertain chemotherapy timing gave 40.8 days. These comparisons cannot resolve residual confounding.

#### 6.4 Treatment order in head and neck cancer

We used the January 2016 Broad Firehose release for the head and neck squamous cell carcinoma project of The Cancer Genome Atlas. We required follow-up beyond day 180 and excluded conflicting survival data and uncertain radiation dates without a confirmed early start. In 459 eligible patients we used radiotherapy by day 180 as the index treatment and systemic drug treatment by that date as the second history. The age- and year-weighted gap ranged from 49.09 to 50.89 percentage points under explicit timing uncertainty. Allowing absent records to be unresolved widened the range to $-42.05$ to 94.64. Of 148 patients with both starts, 68 had coincident dates and 39 began radiotherapy first. This illustrates the distinction between co-occurrence and order within the same reporting infrastructure. It provides no independent validation of breast cancer survival effects.
